# Locally Aggressive Fibro-Osseous Tumour of Bone: an *MDM2*-non-amplified mimic of low-grade central osteosarcoma

**DOI:** 10.64898/2026.12.07.26369607

**Authors:** F Haglund de Flon, P O’Donnell, V Ivanchuk, K Jones, Y Lin, R Tirabosco, I van Belzen, S De Noon, I Cortés-Ciriano, AM Flanagan, F Amary

## Abstract

Low-grade central osteosarcoma (LGCOS) is a permeative bone-forming tumour with fibro-osseous morphology that is conventionally characterised by amplification of 12q13–15 encompassing *MDM2* and *CDK4*. In addition, there are morphologically identical tumours lacking the amplicon that are challenging to classify and are often diagnosed and treated as osteosarcoma. However, their clinical outcome has not been established. We report on 52 intramedullary fibro-osseous bone-forming tumours diagnosed as LGCOS at two sarcoma referral centres over 15 years, reviewed centrally and assessed by *MDM2* fluorescence in situ hybridisation: 27 *MDM2*-amplified and 25 *MDM2*-non-amplified. Ten *MDM2*-non-amplified and six *MDM2*-amplified tumours underwent paired tumour–germline whole genome sequencing, and ten underwent DNA methylation profiling. The groups did not differ significantly in age, sex, anatomical site or morphology. High-grade transformation was present in 16 of 27 *MDM2*-amplified tumours and in none of 25 *MDM2*-non-amplified tumours (P < 0.001); adjuvant chemotherapy was given to 11 patients with an *MDM2-*amplified tumour and to none with an *MDM2*-non-amplified tumour. Five patients with an *MDM2*-amplified tumour died (four of disease, one of undetermined cause), whereas none of those with an *MDM2*-non-amplified tumour developed metastasis or died (median follow-up 53 and 42 months, respectively). Of 10 *MDM2*-non-amplified genomes, six showed chromosome 12 chromothripsis involving the whole chromosome and confirmed the absence of a 12q13–15 amplicon, and four showed other non-recurrent alterations. On methylation profiling the *MDM2*-non-amplified tumours formed a cluster between fibrous dysplasia and parosteal osteosarcoma and separate from high-grade osteosarcoma. Tumours lacking *MDM2* amplification behaved as locally aggressive lesions rather than malignant neoplasms. We propose the term locally aggressive fibro-osseous tumour of bone (LAFOT), together with diagnostic criteria.

Longer follow-up and independent series are required to exclude late transformation.

## Introduction

Low-grade central osteosarcoma (LGCOS) is a rare bone-forming tumour characterised by intramedullary growth, deceptively bland morphology, indolent clinical behaviour and a propensity for local recurrence and dedifferentiation.^1,2^ It accounts for 1% to 2% of osteosarcomas.^1,3^ It typically affects adolescents and young adults, with a peak in the second to fourth decades, and shows a predilection for the metaphysis and metadiaphysis of the long bones, most often the distal femur, proximal tibia and proximal humerus.

Radiologically, LGCOS is a metaphyseal or metadiaphyseal lesion of lytic or mixed density. Features indicating slow growth include expansile osseous remodelling, a narrow zone of transition and peripheral sclerosis: they may show central ground-glass density or trabeculation/septation. These coexist with features indicating local aggression, such as cortical destruction and an extra-osseous mass, but the tumour is generally contained by an elevated periosteum. The imaging features frequently suggest a more aggressive tumour than the histology and this discrepancy is itself a recognised diagnostic prompt.^4^

Histologically, LGCOS consists of a moderately cellular fibroblastic cell population producing variable amounts of woven bone that lack conspicuous osteoblastic rimming. The tumour cells show mild cytological atypia and low mitotic activity, and permeates cancellous bone. The architecture can mimic fibrous dysplasia, but a permeative growth with entrapment of host bone, subtle atypia and absence of *GNAS* mutation allow the distinction.^5–7^ Other diagnoses to be considered include solid aneurysmal bone cyst, giant cell-poor giant cell tumour of bone and osteofibrous dysplasia, which can be classified by recurrent *USP6* rearrangements,^8^ H3.3 G34W immunohistochemistry or DNA sequencing of the *H3-3A* hotspot,^9^ and cytokeratin expression, respectively. Desmoplastic fibroma, for which there are no objective diagnostic criteria, also enters the differential diagnosis.

Dedifferentiated LGCOS, also referred to as high-grade transformation, is represented by a high-grade sarcomatous component, which may occur either at presentation or at recurrence and carries a worse prognosis.^10^High-grade transformation occurs in 15–40% of low-grade central osteosarcomas, either at presentation or at recurrence,^10,11^ and this shapes both the surgical plan and the use of adjuvant chemotherapy.

Amplification of 12q13–15, encompassing *MDM2* and *CDK4*, is a useful diagnostic adjunct for distinguishing low-grade osteosarcoma from its benign fibro-osseous mimics with high specificity.^5,6^ Reported frequencies of *MDM2* amplification in LGCOS range from 29% to 100%, but the true figure has not been established in a rigorous manner: the estimates derive from small series and differ in whether amplification was assessed by immunohistochemistry, fluorescence in situ hybridisation (FISH), comparative genomic hybridisation or sequencing.^11–14^ This range also reflects the criteria by which LGCOS is defined, as tumours that meet the morphological criteria but lack the amplicon have been reported both as low-grade osteosarcoma^5^ and as atypical fibro-osseous lesions of uncertain malignant potential;^11^ if *MDM2* amplification is considered essential for the diagnosis, this would explain why some series report a frequency of 100%. It is not known whether the risk of transformation, or overall survival, is the same for these tumours with and without *MDM2* amplification. Interestingly, Saoud et al. reported two fibro-osseous lesions of bone with isolated chromosome 12 chromothripsis in the absence of *MDM2* and *CDK4* amplification and raised the possibility that chromothripsis is an early event preceding *MDM2* amplification, or a mechanism by which fibro-osseous lesions progress to LGCOS.^11^

In both the fifth^15^ and the sixth^3^ editions of the WHO Classification of Soft Tissue and Bone Tumours, *MDM2* amplification is a desirable rather than an essential criterion for the diagnosis of low-grade central osteosarcoma. Hence, tumours with the morphological and radiological features of LGCOS can be diagnosed as osteosarcoma whether or not they carry the amplicon. The published evidence on such tumours is limited to small series in which *MDM2* status, morphology and outcome were not analysed together, and the behaviour of morphologically identical tumours without the amplicon has not been described. Whether patients with these genetically different tumours should receive the same treatment, and whether *MDM2* amplification should become an essential criterion for classifying LGCOS, are therefore open questions. Here, we describe the clinicopathological and imaging features, genomic and epigenomic findings, and clinical outcome of patients with tumours fulfilling the imaging and histopathological criteria of LGCOS but lacking *MDM2* amplification. We compare these data with those of their *MDM2*-amplified counterparts. Based on our findings, we propose the term locally aggressive fibro-osseous tumour of bone (LAFOT) for these tumours and suggest criteria for its diagnosis.

## Materials and Methods

### Patients and case selection

Fifty-two cases were retrieved over a 15-year period from the pathology archives of the Royal National Orthopaedic Hospital (RNOH) and Karolinska University Hospital. Eligible cases were intramedullary fibro-osseous bone tumours diagnosed as low-grade central osteosarcoma or low-grade spindle cell sarcoma of bone, not otherwise specified, with material available for *MDM2* FISH, which was required to be informative. Surface (parosteal and periosteal) lesions were not included.

### Case review

All available haematoxylin and eosin–stained slides were reviewed by three experienced bone and soft tissue pathologists (FA, FHdF, AMF). The morphology was described for each case. High-grade transformation was defined as an abrupt transition to a sarcomatous component with increased cellularity, marked nuclear atypia, brisk mitotic activity and/or necrosis, at presentation or at recurrence.

### Imaging review

Preoperative radiographs, computed tomography and magnetic resonance imaging were reviewed by a specialist musculoskeletal radiologist (PO’D). Recorded features included lesion location within the bone, matrix, margin and zone of transition, endosteal scalloping, cortical thinning, cortical breach, periosteal reaction, extraosseous extension, internal septation, peripheral sclerosis, cystic change or fluid–fluid levels and interval growth on serial studies where available. Imaging was available for review in 19 of the 25 *MDM2*-non-amplified tumours (18 intramedullary and one intracortical) and in 12 of the 27 *MDM2*-amplified tumours.

### Ancillary diagnostic testing

Immunohistochemistry, FISH and genetic analysis were performed as part of the diagnostic work-up at the time of original reporting or during the review process for this study. The ancillary methods were determined by the differential diagnosis in each case and by the assays available at the time and were not uniform across the cohort. The tests performed on each case are listed in Supplementary Table S1.

Antibodies applied for differential diagnostic purposes were H3.3 G34W, H3.3 K36M, c-FOS and pan-cytokeratin (MNF116, AE1/AE3), with appropriate controls. Interphase FISH was performed for *MDM2* (12q15) with a chromosome 12 centromeric reference probe, using either the Vysis *MDM2*/CEP12 FISH probe (Abbott Molecular, USA) or the ZytoLight SPEC *MDM2*/CEN12 dual-colour probe (ZytoVision, Germany), scoring at least 50 non-overlapping tumour nuclei.

Amplification was defined as an *MDM2*:CEP12 ratio ≥2.0 or the presence of signal clusters. A proportional increase in both signals without an increased ratio was recorded as polysomy and classified as non-amplified. Ratios between 1.5 and 2.0 were regarded as borderline; in the single borderline case (case 9), *MDM2* status was assigned from the whole genome sequencing copy number (*MDM2* 7 copies, *CDK4* 11 copies) and the tumour was classified as *MDM2*-amplified. Group assignment was based on *MDM2* copy number alone; gain of *CDK4* without *MDM2* amplification (case 5; *CDK4* 7 copies, *MDM2* 2 copies) was classified as *MDM2*-non-amplified.

Bidirectional Sanger sequencing of *GNAS* (exons 8 and 9) and, where indicated, *USP6* rearrangement testing was performed on DNA extracted from formalin-fixed paraffin-embedded tissue, to exclude fibrous dysplasia and aneurysmal bone cyst, respectively.

### Whole genome sequencing

Paired tumour and germline whole genome sequencing was performed on fresh-frozen tumour and matched blood or normal tissue. One case from Karolinska was sequenced using formalin-fixed paraffin-embedded tissue. RNOH cases were sequenced within the Genomics England 100,000 Genomes Project or the NHS Genomic Medicine Service^16^ and analysed with the Genomics England cancer pipeline (Cancer Genome Analysis Guide v2.47 to v5.3.4); Karolinska cases were sequenced at the Genomic Medicine Centre Karolinska (Clinical Genomics, SciLifeLab), Stockholm, and processed with the nf-core/oncoanalyser pipeline (version 1.0). Somatic small variants, copy number variants, structural variants, ploidy, tumour mutational burden, mutational signatures and chromothripsis^17–19^ were reviewed. Variant coordinates refer to GRCh38.

### DNA methylation profiling

Genome-wide DNA methylation profiling was performed on 10 study tumours (seven *MDM2*-non-amplified and three *MDM2*-amplified) to establish whether these tumours fall within an existing methylation class or form a group of their own. Samples were processed on the Illumina Infinium MethylationEPIC v2.0 BeadChip array at Life and Brain GmbH (Bonn, Germany).

Four reference cohorts were used, selecting only those entities which were directly relevant to low-grade central osteosarcoma: the pan-sarcoma cohort of Koelsche et al^20^ (GSE140686), the bone and soft tissue cohort of Lyskjær et al^21^ (E-MTAB-9875), the two *MDM2*-non-amplified fibro-osseous tumours with chromosome 12 chromothripsis reported by Saoud et al,^11^ made available by the authors, and an in-house Karolinska sarcoma cohort. The combined reference cohort comprised 740 samples; the study tumours and the five LGCOS of the Lyskjær cohort were projected onto this reference.

Raw IDAT files were processed in R 4.6.1 using SeSAMe 1.30.1^22^ and sesameData 1.30.0 with the QCDPB preprocessing function code (quality masking, channel inference, non-linear dye bias correction, pOOBAH detection masking and noob background subtraction). Probes were restricted to those present on all array platforms (HM450, EPIC, EPICv2). Probes overlapping single-nucleotide polymorphisms, cross-reactive probes, probes on the sex chromosomes and probes undetected in more than 10% of samples were removed. Missing values were imputed with the probe median after correcting on M-values for array type and tissue material with limma 3.68.4.^23^ Tumours were also classified using the Epignostix sarcoma classifier version 13.1 (Heidelberg Epignostix GmbH, Heidelberg, Germany).^20^ For unsupervised analysis, dimensionality reduction was performed by Uniform Manifold Approximation and Projection (UMAP;^24^ uwot 0.2.5) on the 10,000 most variable CpG sites by principal component analysis. The study cases were then projected onto the fitted reference without contributing to it.

### Statistical analysis

No formal sample size calculation was possible, as the cohort comprised all eligible cases. With 25 and 27 patients per group, the study had 80% power (two-sided Fisher exact test, α = 0.05) to detect a difference in high-grade transformation of 52% versus 15%. Smaller differences cannot be excluded. Patient survival and subgroup comparisons were not powered and are reported descriptively.

Continuous variables are summarised as median (range) and compared with the Mann–Whitney U test; categorical variables as counts (percentages) and compared with the Fisher exact test. Overall survival was measured from the date of definitive surgery to death from any cause, with patients alive at last contact censored, estimated by the Kaplan–Meier method with Greenwood log–log confidence intervals and compared by the log-rank test. Because the hazard was zero throughout follow-up in one arm, the proportional hazards assumption does not hold, and no hazard ratio is reported; the difference in restricted mean survival time (RMST) to 10 years is given instead. Two-sided P < 0.05 was considered significant. Analyses were performed in Python 3.12 (pandas, SciPy).

## Results

### Cohort composition and clinical features

Fifty-two centrally located fibro-osseous bone tumours met the inclusion criteria: 25 without *MDM2* amplification and 27 with *MDM2* amplification. Twenty-four of the 25 *MDM2*-non-amplified cases had been diagnosed as low-grade central osteosarcoma and one as low-grade spindle cell sarcoma of bone, not otherwise specified (NOS). Within the *MDM2*-non-amplified group the *MDM2*:CEP12 ratio was below 2.0 in all 25; chromosome 12 polysomy without an increased ratio was recorded in three (cases 4, 8 and 17), and in the two of these that underwent whole genome sequencing (cases 4 and 8) it corresponded to a gained, chromothriptic chromosome 12.

The two groups were compared demographically and by anatomical site (Table 1, Figure 1). The clinical course of all *MDM2*-non-amplified cases was slow, with symptoms evolving over months to years and radiological progression documented over more than 10 years in two patients.

**Figure 1.**
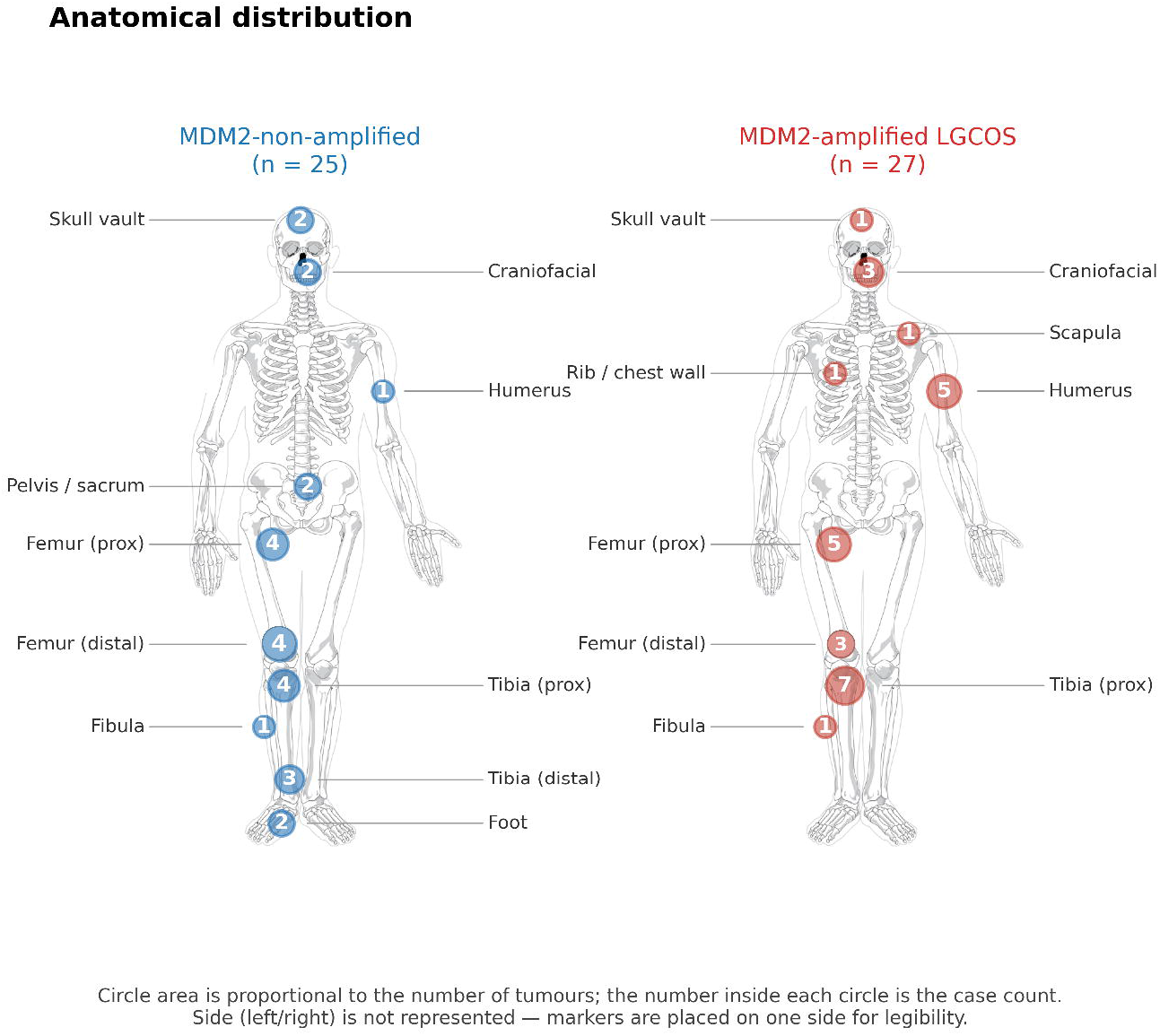
Anatomical distribution of *MDM2*-non-amplified (left, n = 25) and *MDM2*-amplified (right, n = 27) LGCOS. Circle positions are identical in the two skeletal maps; the number inside each circle is the case count. Laterality is not represented. Both groups centre on the distal femur and proximal tibia, and long-bone location accounted for 21 of 27 amplified and 17 of 25 non-amplified tumours.

**Table 1.** Clinicopathological features of *MDM2*-amplified and non-amplified LGCOS.

| **Characteristic** | ***MDM2*-non-amplified (n = 25)** | ***MDM2*-amplified LGCOS (n = 27)** | **P value** |
|---|---|---|---|
| Age at surgery, median (range), y | 23.5 (9–68) | 33 (11–64) | 0.43 |
| Male sex, n (%) | 14 (56) | 16 (59) | 1.00 |
| Largest dimension, median (range), mm | 60 (23–125) | 90 (32–185) | 0.05 |
| Long-bone location, n (%) | 17 (68) | 21 (78) | 0.54 |
| High-grade transformation, n (%) | 0 (0) | 16 (59) | <0.001 |
| Adjuvant chemotherapy, n (%) | 0 (0) | 11 (41) | <0.001 |
| Death from any cause, n | 0 | 5 | 0.09 |
| Follow-up, median (range), months | 53 (2–182); n = 19 | 42 (8–180); n = 19 |  |

LGCOS, low-grade central osteosarcoma. P values from the Mann–Whitney U test (continuous variables) or the Fisher exact test (categorical variables); survival compared by the log-rank test. Size was recorded in 17 non-amplified and 23 amplified cases; age in 24 non-amplified cases.

### Imaging

Imaging was available for review in 19 of the 25 *MDM2*-non-amplified tumours (Figure 2); all but one, a cytokeratin-negative intracortical lesion of the distal tibia, were intramedullary. Radiographic features included a lytic component (n = 6), sclerosis suggesting a bone-forming component (n = 5), ground-glass density (n = 6), trabeculation or internal septation (n = 9) and peripheral sclerosis (n = 5). An extraosseous mass was seen in 12, which was generally small and contained by periosteum (n = 11). Cortical destruction was recorded in nine cases, with expansile remodelling, usually mild, seen in eight cases. The imaging appearance was considered consistent with LGCOS in 17 of 19: aggressive features were seen in eight cases (42%) and one tumour resembled conventional osteosarcoma. Serial imaging, where available, showed slow but measurable interval growth, including progression over 14 years in one patient.

**Figure 2.**
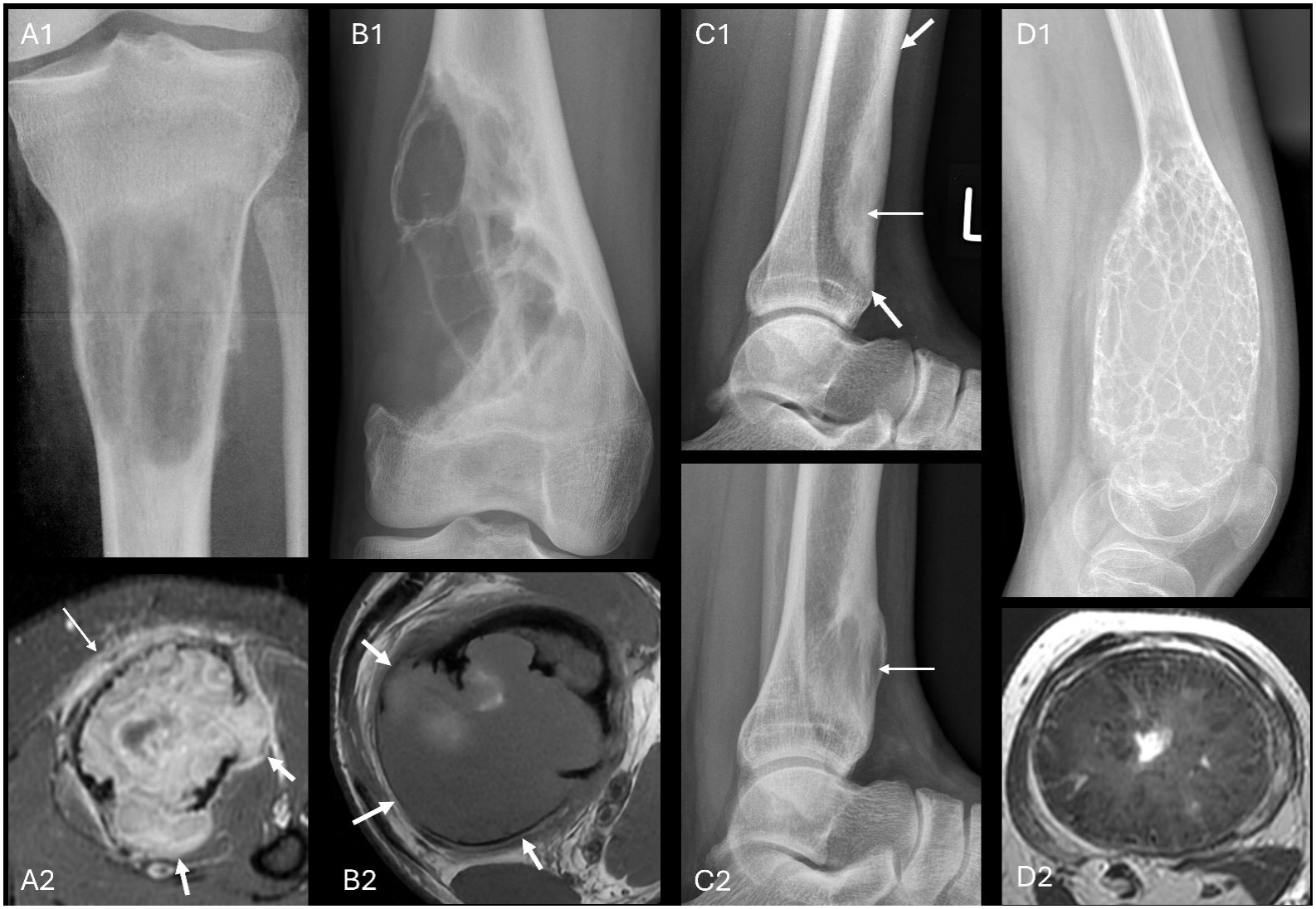
Imaging of *MDM2*-non-amplified LGCOS. **(A1)** AP radiograph of the left tibia showing a lucent lesion in the diametaphysis with subtle septation and mild expansile remodelling. Other indolent features include a narrow zone of transition and a sclerotic proximal margin. However, cortical permeation (subtle cortical lucencies) suggests an aggressive lesion. **(A2)** Axial T1 fat-saturated post-contrast MR image shows a diffusely enhancing tumour with a small central focus of necrosis, marked cortical thinning, periosteal enhancement (thin arrow) and multiple cortical breaches (thick arrows). **(B1)** AP radiograph of the right distal femur showing a predominantly lucent lesion with thick osseous septa. There are non-aggressive features (a narrow zone of transition, a sclerotic margin and cortical thickening medially), but the lateral cortex is destroyed. **(B2)** Axial proton density MR image shows a large posterolateral extraosseous mass, contained by the slender hypointense periosteum (arrows). **(C1)** Lateral radiograph of the left distal tibia showing well-defined eccentric ground-glass density and subtle cortical thickening anteriorly. Subtle internal lucencies are noted. The patient was asymptomatic. **(C2)** Lateral radiograph of the left distal tibia 14 years later, when the lesion became painful. Enlargement of the distal aspect of the lesion at the site of faint lucency seen on the original study (thin arrows in C1 and C2), with intracortical extension. **(D1)** Lateral radiograph of the left distal femur showing a diametaphyseal tumour with multiple thin osseous septa and marked expansile remodelling. A small area of intramedullary lucency without septation is seen proximally. **(D2)** Axial T2-weighted MR image shows a small central focus of fluid signal within a homogeneously hypointense tumour. The low-signal margin corresponds to intact surrounding cortex and periosteum.

Possible alternative radiographic diagnoses were fibrous dysplasia (n = 2), excluded on MRI by the presence of a small extra-osseous mass, and single cases of desmoplastic fibroma, haemangioma, osteoma and giant cell tumour of bone.

Imaging was reviewed in 12 *MDM2*-amplified tumours. They showed overlapping imaging appearances, often indistinguishable from tumours without *MDM2* amplification, with ground-glass density (n = 5), sclerosis suggesting bone formation (n = 5) and cortical destruction (n = 4). An extraosseous mass was seen in a greater proportion of these cases (n = 10) and in six of these it was not contained by periosteum. Imaging suggested an aggressive or frankly malignant lesion in eight cases (62%). Possible alternative diagnoses included spindle cell sarcoma of bone, conventional osteosarcoma, a bimorphic tumour suggesting high-grade transformation of a LGCOS and mesenchymal chondrosarcoma.

### Histology

The *MDM2*-non-amplified tumours showed a variable appearance, chiefly in the amount of bone formation (Figure 3). The dominant pattern was a moderately cellular fibro-osseous tumour of bland to mildly atypical spindle cells in a fascicular or storiform arrangement, in a variably collagenous stroma. Mitotic activity was less than 4 per 10 high-power fields (∼2 mm^2^) and necrosis was absent in all 25 cases.

**Figure 3.**
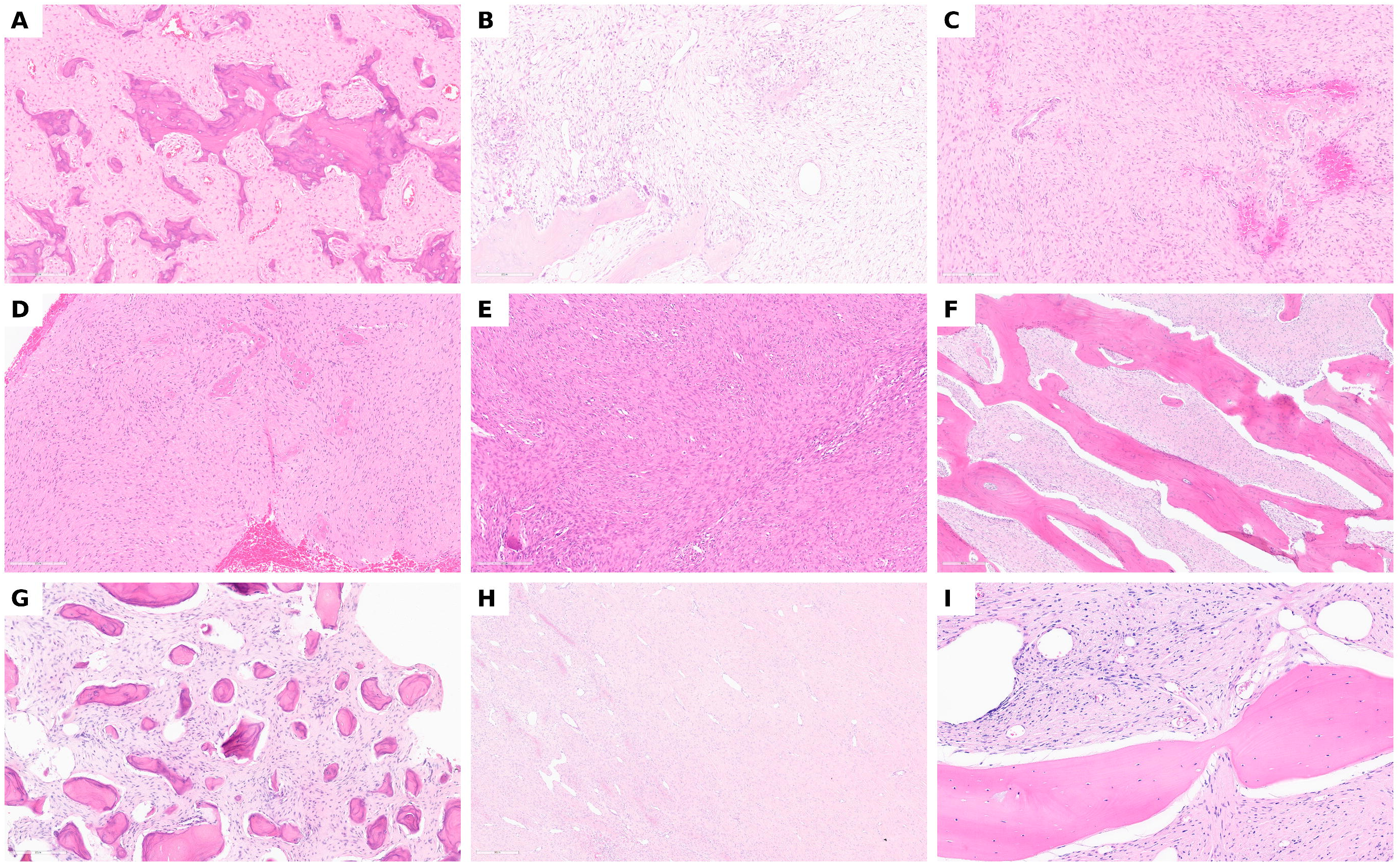
Histology of *MDM2*-non-amplified tumours (locally aggressive fibro-osseous tumour of bone, LAFOT). **(A)** Permeative growth: irregular anastomosing trabeculae of woven bone with inconspicuous osteoblastic rimming, set in a moderately cellular bland spindle cell stroma that infiltrates between and entraps pre-existing host trabeculae. **(B)** Fascicular spindle cell proliferation with only focal bone formation, permeating along and entrapping a host lamellar trabecula at the advancing edge. **(C)** Predominantly fibrous area with sparse woven bone and a fascicular, mildly atypical spindle cell population. **(D)** Fibro-osseous tumour with limited woven bone formation and a cellular spindle cell stroma. **(E)** Cellular fascicular spindle cell tumour with very little bone formation. **(F)** Parallel, parosteal osteosarcoma-like trabeculae of mature-appearing bone. **(G)** Cementum-like, psammomatous ossicles within a fibrous stroma. **(H)** Desmoplastic fibroma-like hypocellular collagenous area with scant bone formation. **(I)** Infiltrative tumour with mild nuclear hyperchromasia permeating between host lamellar bone trabeculae. Haematoxylin and eosin; scale bars as shown.

Neoplastic bone formation was present in every case, most often as irregular trabeculae of woven bone or osteoid in short (fibrous-dysplasia-like) or parallel (parosteal-like) configurations. In eight cases, bone production closely mimicked fibrous dysplasia, in three there were osteoblastoma-like or sclerosing fibro-osseous areas; there was minimal or absent osteoblastic rimming in all cases.

Cementum-like or psammomatous calcification was noted in four cases. Permeative growth was present in all cases, with entrapment of host lamellar bone, endosteal new bone formation or cortical permeation. Several tumours breached the cortex and elevated the periosteum but remained largely confined within it; extra-periosteal soft tissue invasion, where present, was focal. Secondary features were aneurysmal bone cyst–like change (n = 3), an osteoclast-rich component (n = 4), reactive fracture callus (n = 2) and a mast cell–rich stroma (n = 3). Apart from high-grade transformation, no histological feature separated *MDM2*-amplified from *MDM2*-non-amplified tumours.

### Whole genome sequencing

Paired tumour–germline whole genome sequencing (WGS) was performed on 10 *MDM2*-non-amplified and six *MDM2*-amplified tumours (Supplementary Table S2).

Chromosome 12 chromothripsis without focal high-level amplification was identified in six of the 10 *MDM2*-non-amplified genomes (60%). These rearrangements spanned the whole chromosome, comprising interleaved structural variants and copy number oscillations with interspersed losses (Figure 4). Copy number within the chromothriptic chromosome oscillated between one and three copies, consistent with chromothripsis of a gained chromosome 12, and no focal amplification was present. By contrast, the six sequenced *MDM2*-amplified tumours showed focal amplification of 12q13–15 (*MDM2* 20 to 49 and *CDK4* 20 to 97 copies in five; 7 and 11 copies, respectively, in case 9) encompassing *MDM2*, *CDK4*, *DDIT3* and *HMGA2*, on a background of segmental chromosome 12q chromothripsis in three cases, and full-length chromosome 12 chromothripsis in three cases (cases 9, 30 and 54).

**Figure 4.**
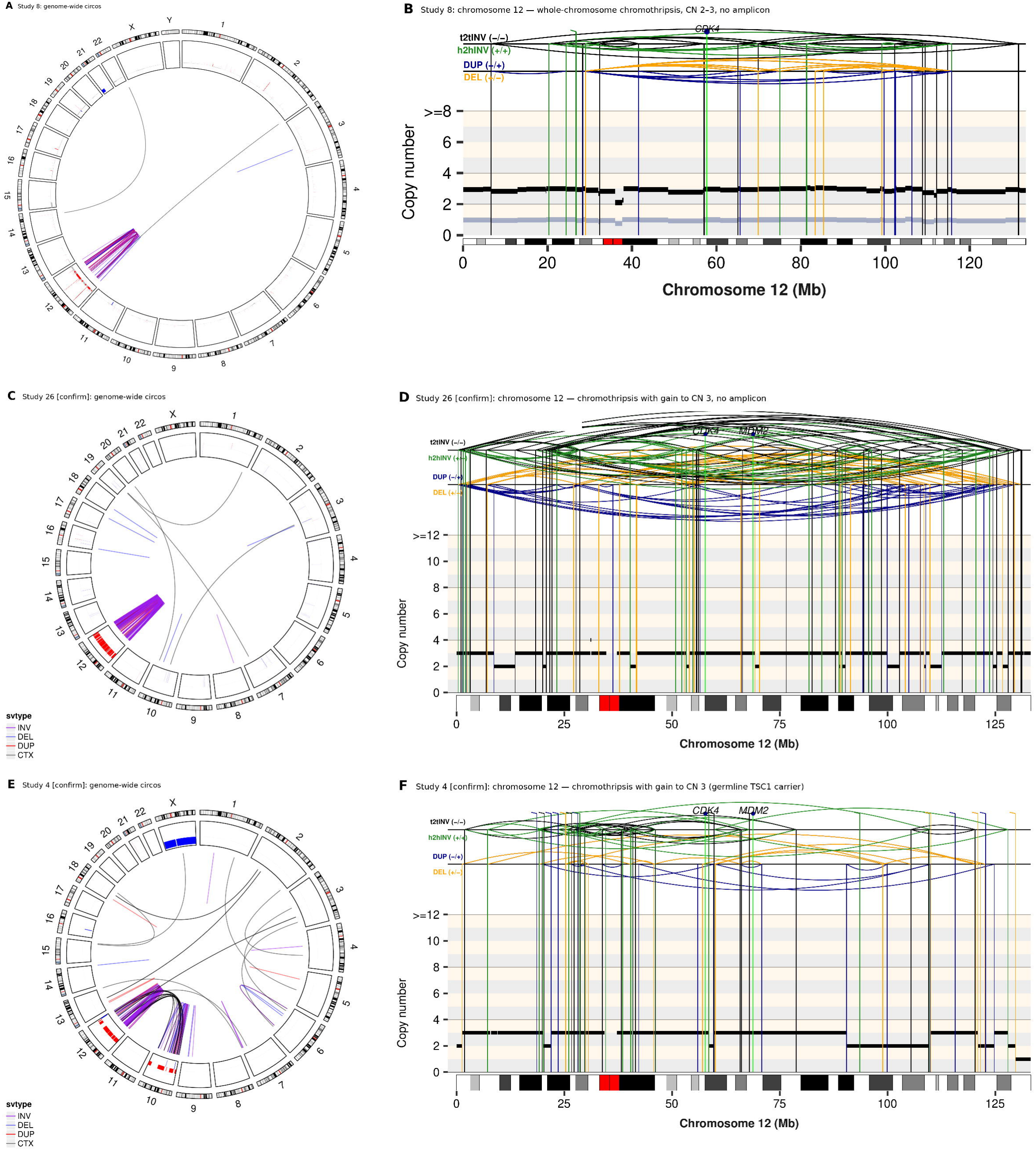
Chromosome 12 chromothripsis in three *MDM2*-non-amplified tumours. Left column, genome-wide circos plots: arcs are structural variants (purple, inversion; blue, deletion; red, duplication; grey, interchromosomal) and the outer rings show copy number gain (red) and loss (blue). Right column, chromosome 12 reconstructions: arcs above the plot are structural variants by breakpoint orientation (black, tail-to-tail inversion; green, head-to-head inversion; blue, duplication-type; orange, deletion-type) and the lower track is total copy number; *CDK4* and *MDM2* are marked. **(A, B)** Case 8: structural variants confined to chromosome 12, with clustered rearrangements across the whole chromosome and copy number oscillating between 2 and 3. **(C, D)** Case 26: rearrangements concentrated on chromosome 12 with gain to copy number 3 along most of its length and no focal amplicon. **(E, F)** Case 4: chromosome 12 chromothripsis with gain to copy number 3 in the tumour carrying the germline *TSC1* variant. In all three tumours *MDM2* and *CDK4* lie within the low-amplitude oscillation without a focal high-level amplicon.

The remaining four *MDM2*-non-amplified tumours showed non-recurrent genomic findings (Supplementary Figures S1–S3): 1) an *ADPRS::DLG2* (formerly *ADPRHL2*) t(1;11)(p34.3;q14.1) translocation; 2) a reciprocal, in-frame *PHC3::FBRS* / *FBRS::PHC3* t(3;16)(q26.2;p11.2) joining a Polycomb Repressive Complex 1 component to a chromatin modifier; 3) a complex low-level rearrangement between 10q, 11p and 14q incorporating an *FRMD6–RAD51B* inversion and partial deletion of *RAD51B* exons 8–11 (calculated tumour content of 17.8%, below the threshold at which ploidy and mutational burden are reliable), and 4) a complex rearrangement of chromosome 7 with segmental amplification involving *EGFR* (CN 9), *RAC1* (CN 8.9), *CARD11* (CN 8.4), *BRAF* (CN 8.4) and *SMO* (CN 8.2), on an otherwise single-copy chromosome, together with an *EZH2* mutation (a component of Polycomb Repressive Complex 2).

One case with chromosome 12 chromothripsis carried a germline *TSC1* c.569G>C p.(Arg190Pro) variant (NM_000368.5; GRCh38) at 27% variant allele frequency, consistent with mosaicism. The variant was classified as likely pathogenic by the reporting laboratory according to the ACMG/AMP criteria^25^. No other germline findings were identified.

### Methylation analysis

The methylomes of 17 tumours (12 *MDM2*-non-amplified and five *MDM2*-amplified) were projected onto the pan-sarcoma reference of Koelsche et al^20^ (Figure 5A) and the assembled bone tumour reference (Figure 5B). In both projections the *MDM2*-non-amplified tumours formed a single major cluster among the fibro-osseous tumours, centred between fibrous dysplasia and parosteal osteosarcoma and adjacent to osteoblastoma and osteofibrous dysplasia/adamantinoma. This cluster also included five previously published *MDM2*-non-amplified cases (two from Saoud et al. and three from Lyskjær et al.) and two *MDM2*-amplified tumours (one study case and one from Lyskjær et al.). Three *MDM2*-amplified tumours clustered with high-grade osteosarcoma in both projections (two study cases and one from Lyskjær et al.). No *MDM2*-non-amplified tumour clustered with high-grade osteosarcoma.

**Figure 5.**
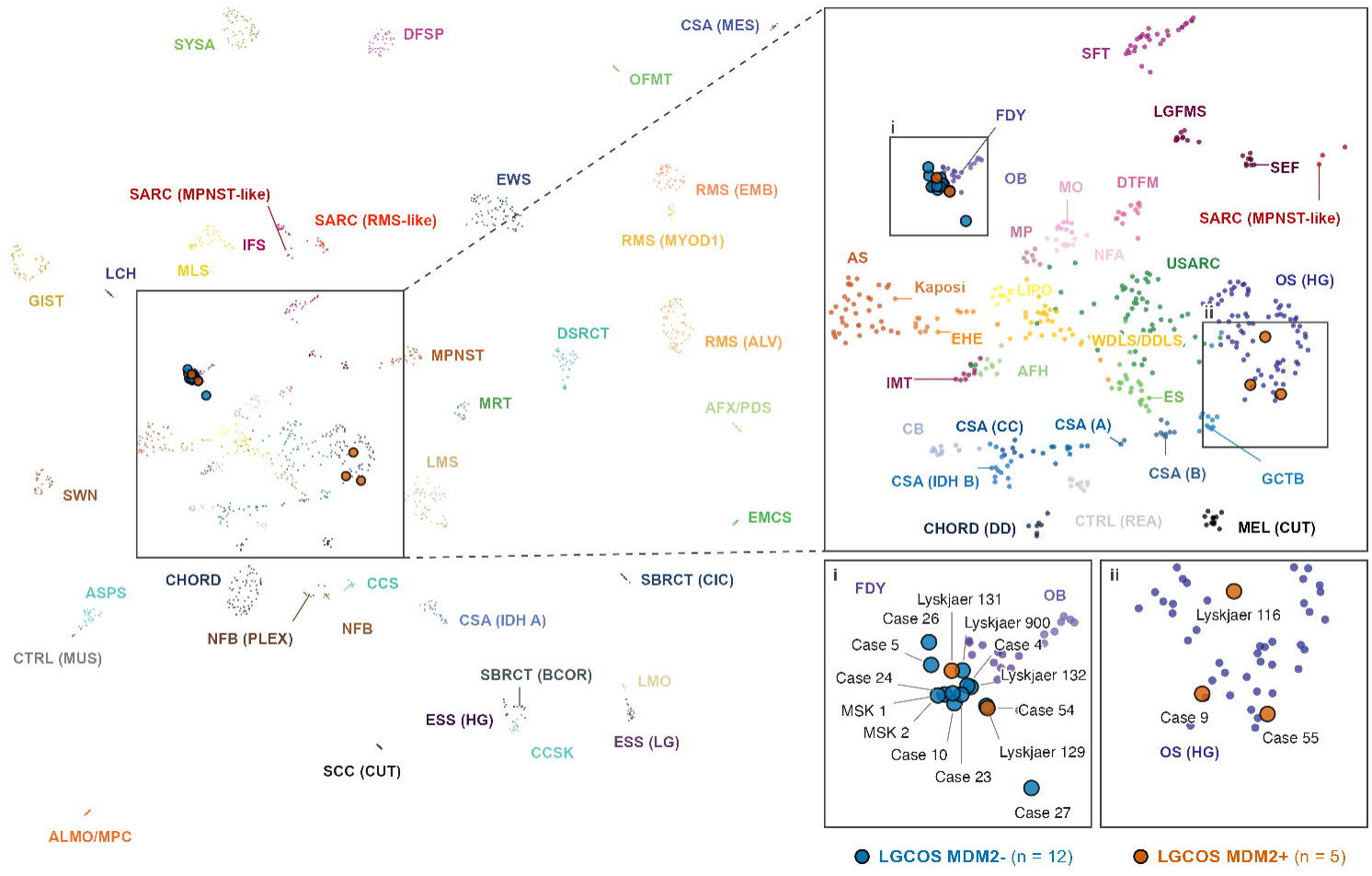
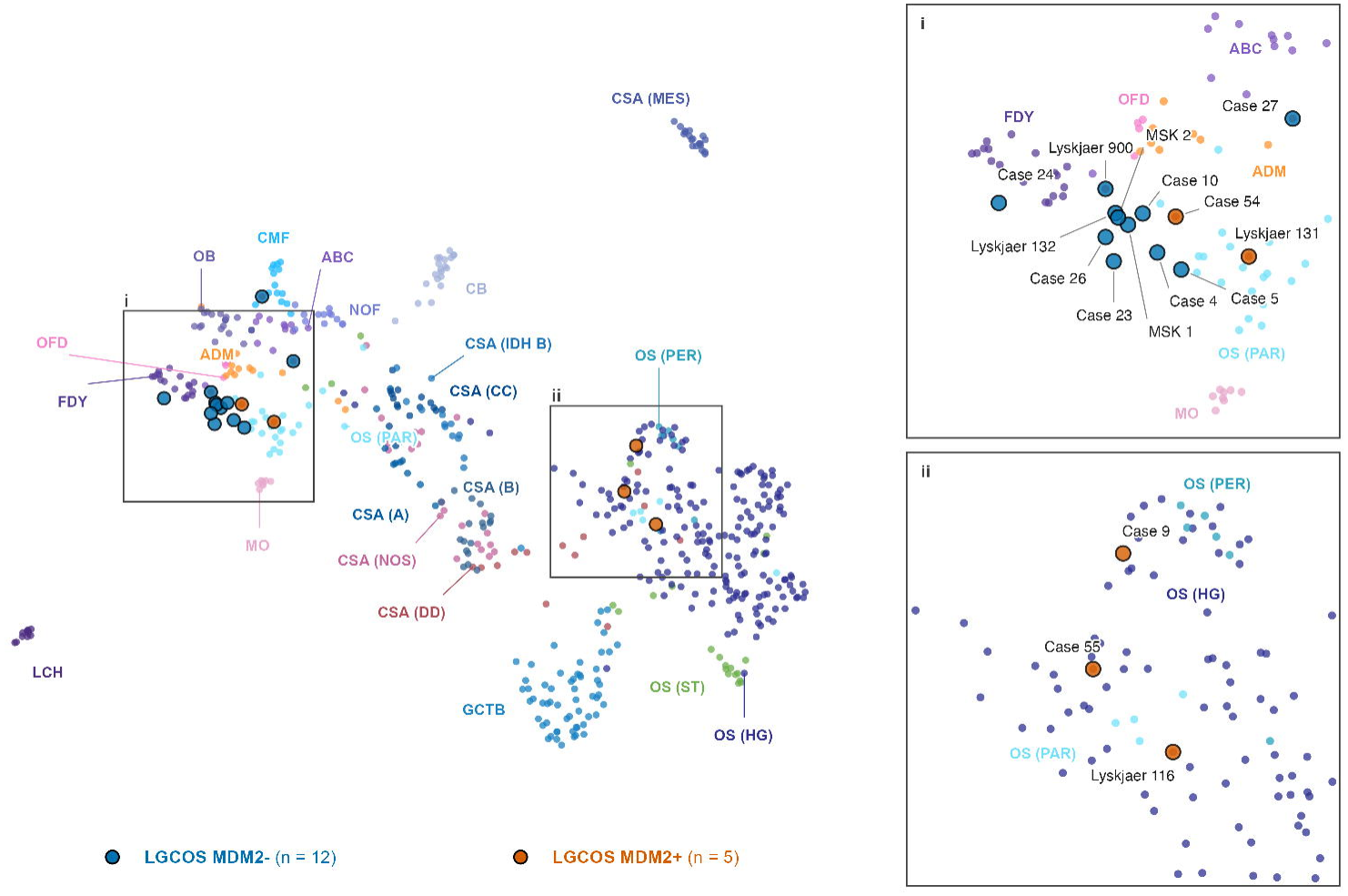
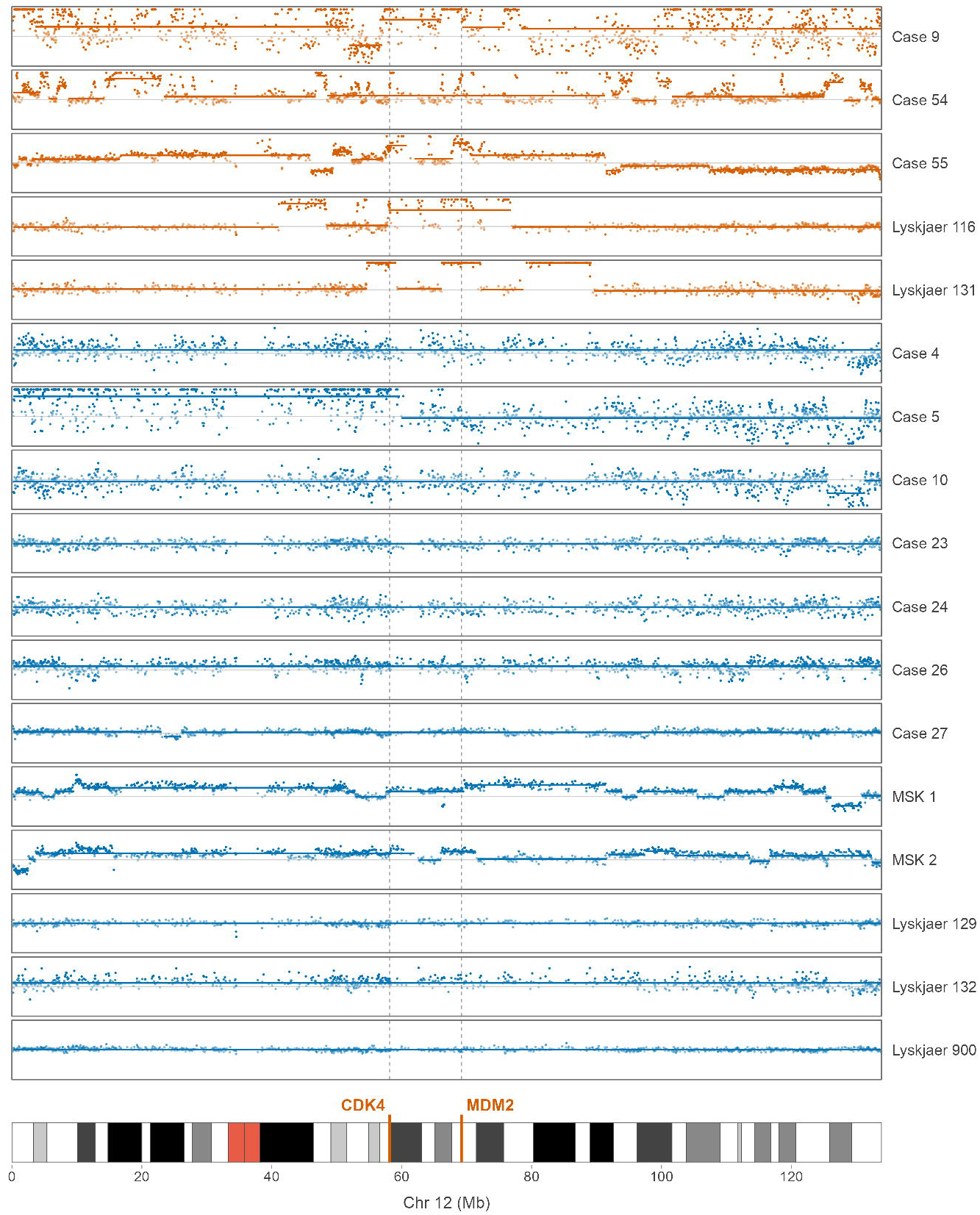
DNA methylation profiling of 17 low-grade central osteosarcomas: 10 study tumours (cases 4, 5, 9, 10, 23, 24, 26, 27, 54 and 55), the two cases of Saoud et al (MSK 1, MSK 2) and five LGCOS from the cohort of Lyskjær et al (Lyskjær 116, 129, 131, 132 and 900). **(A)** UMAP projection onto the pan-sarcoma reference of Koelsche et al, with the boxed region enlarged and the two LGCOS clusters shown as insets. **(B)** UMAP projection onto the bone tumour reference, with the two LGCOS clusters enlarged. Reference samples are coloured by entity; study tumours are shown as large circles coloured by *MDM2* status (blue, non-amplified, n = 12; orange, amplified, n = 5) and labelled by case identifier. The non-amplified tumours form a single cluster between fibrous dysplasia, osteoblastoma and parosteal osteosarcoma; cases 9 and 55 and Lyskjær 116, all *MDM2*-amplified, project with high-grade osteosarcoma. **(C)** Copy number profiles of chromosome 12 inferred from the methylation arrays for the same 17 tumours, ordered with *MDM2*-amplified tumours (orange) above non-amplified tumours (blue); the positions of *CDK4* and *MDM2* are marked on the ideogram. Focal gains at 12q13–15 are seen in the amplified tumours, whereas the non-amplified tumours show flat or broadly oscillating low-amplitude profiles.

The Epignostix sarcoma classifier v13.1 gave a calibrated match (score ≥0.9) in one *MDM2*-non-amplified study tumour, case 27, classified as non-ossifying fibroma (0.96); among the *MDM2*-amplified tumours, case 55 matched osteosarcoma (>0.99). Low-grade central osteosarcoma was not predicted for any study tumour irrespective of *MDM2* status, and the sub-threshold scores of the *MDM2*-non-amplified tumours were distributed across the benign fibro-osseous classes, consistent with the position of their cluster on the UMAP projections.

Copy number profiles inferred from the arrays (Figure 5C) showed focal gains at 12q13–15 encompassing *CDK4* and *MDM2* in case 55 and in Lyskjær cases 116 and 131, a complex pattern of segmental gains in case 54, and a noisy, broadly rearranged chromosome 12 without a focal peak in case 9. The *MDM2*-non-amplified tumours showed flat profiles or low-amplitude segmental change (gain of 12p in case 5; terminal 12q change in cases 4 and 10). Notably, cases 26 and 27, in which WGS demonstrated full-length chromosome 12 chromothripsis, had flat or near-flat array-derived profiles.

### High-grade transformation and clinical outcome

High-grade transformation, at presentation or at recurrence, was documented in 16 of 27 *MDM2*-amplified tumours (59%; 95% CI 41–75) and in none of the 25 *MDM2*-non-amplified cases (0%; 95% CI 0–13) (P < 0.001, Fisher exact test). Transformed areas showed an abrupt transition to higher-grade morphology with increased cellularity, marked cytological atypia, brisk mitotic activity and focal necrosis, arising in a background of conventional low-grade osteosarcoma. Adjuvant chemotherapy was administered to 11 of 27 patients with an *MDM2*-amplified tumour (41%), in each instance because a high-grade component was present, and to none of the 25 patients with an *MDM2*-non-amplified tumour (P < 0.001). Among *MDM2*-amplified tumours without a high-grade component, none of the seven with evaluable follow-up (median 3.5 years, range 0.7–15.0) recurred or died.

Outcome data were available for 20 of the 25 patients with an *MDM2*-non-amplified tumour. All 20 were alive at last contact, 18 without evidence of disease and two alive with local disease remaining after surgery without progression; no patient developed metastasis and none underwent high-grade transformation. A follow-up interval could be calculated in 19, with a median of 53 months (range 2–182). Fourteen underwent R0 resection (marginal in five, wide in five, not further specified in four), six were treated by curettage alone, one had not been resected at the time of analysis and margin status was not recorded in four. No patient in this group received chemotherapy. The six patients treated by curettage alone, a procedure regarded as inadequate for osteosarcoma, showed no disease progression over the available follow-up, which was short in most (median 0.5 years, range 0.3–15.2, in the four with a calculable interval).

In the *MDM2*-amplified group, outcome data were available for 20 of 27 patients and a follow-up interval could be calculated in 19, with a median of 42 months (range 8–180). Five patients died, four of disease and one of undetermined cause; all five had a histologically documented high-grade component. One patient was alive with disease.

Kaplan–Meier estimates are shown in Figure 6. Five-year overall survival was 100% in the *MDM2*-non-amplified group and 79% (95% CI 47–93) in the *MDM2*-amplified group. The log-rank test did not reach significance (P = 0.09), which is expected with four evaluable events and none in the *MDM2*-non-amplified arm; the difference in restricted mean survival time to 10 years was 1.62 years (95% CI 0.0 to 3.4). Because no death occurred in the *MDM2*-non-amplified arm the hazard is zero throughout follow-up and no hazard ratio is estimable.

**Figure 6.**
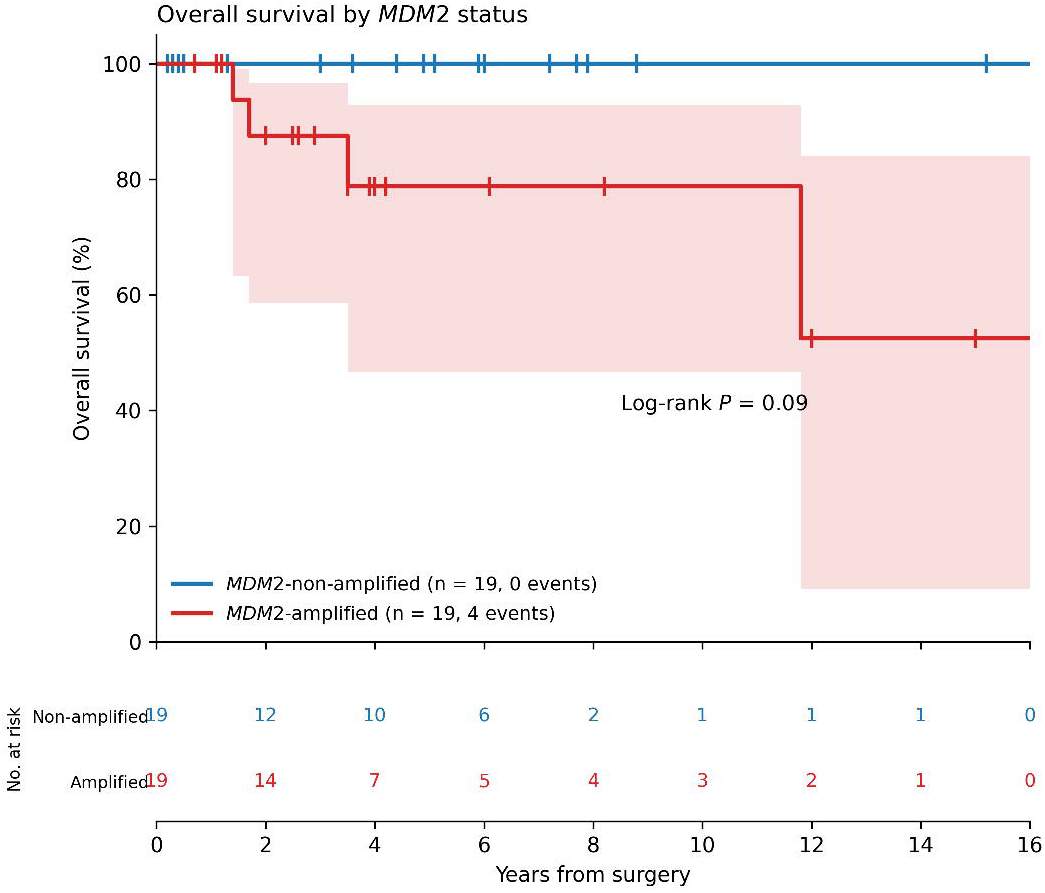
Kaplan–Meier estimates of overall survival by *MDM2* status, measured from the date of definitive surgery. Shaded bands are 95% Greenwood log–log confidence intervals; vertical ticks indicate censored observations; numbers at risk are shown below the axis. No deaths occurred among the 19 patients with an *MDM2*-non-amplified tumour and calculable follow-up, compared with four deaths among the 19 patients with an *MDM2*-amplified tumour and calculable follow-up; log-rank P = 0.09, and the difference in restricted mean survival time to 10 years was 1.62 years (95% CI 0.0 to 3.4).

## Discussion

In the WHO classification, *MDM2* amplification is a desirable rather than an essential criterion for low-grade central osteosarcoma (LGCOS),^3^ so histologically indistinguishable tumours that lack the amplification are currently diagnosed, and often treated, as osteosarcoma. To our knowledge, this is the largest reported series of *MDM2*-non-amplified tumours with the morphological and radiological features of LGCOS: 25 tumours, with clinical follow-up in 20 and whole genome sequencing in 10, compared directly with 27 *MDM2*-amplified LGCOS from the same two centres. The groups did not differ significantly in age, sex, anatomical site or morphology, but their behaviour differed markedly. High-grade transformation occurred in 16 of 27 *MDM2*-amplified tumours and in none of 25 *MDM2*-non-amplified tumours. Five patients with an *MDM2*-amplified tumour died, four of disease, whereas no patient with an *MDM2*-non-amplified tumour and available follow-up developed metastasis or died. The adverse outcome of LGCOS appears to be mediated by high-grade transformation, which in this series was present only in *MDM2*-amplified tumours. The discriminator between the groups is therefore molecular rather than morphological. On methylation profiling, likewise, the *MDM2*-non-amplified tumours formed a major cluster among the fibro-osseous lesions, and only *MDM2*-amplified tumours clustered with high-grade osteosarcoma.

A diagnosis of LGCOS implies the potential for progression to systemic disease, the standard of care of which is wide, generally *en bloc*, resection and, where a high-grade component is present, chemotherapy may be considered. It also has lasting implications for the patient’s understanding of their prognosis and for other aspects of their lives. Our outcome data provide no evidence that patients with *MDM2*-non-amplified tumours should be subjected to these consequences.

Full-length chromosome 12 chromothripsis was the most frequent genomic finding in the *MDM2*-non-amplified tumours, present in six of the 10 that underwent WGS, and had previously been described only in the two cases of Saoud et al.^11^ In these tumours, *MDM2* absolute copy number did not exceed three. The *MDM2*-amplified tumours showed a different pattern: in three, chromothripsis was segmental and centred on the 12q13–15 amplicon, and in three it involved the whole chromosome but with a markedly higher density of rearrangements at 12q13–15.

Because chromosome 12 chromothripsis was the only somatic alteration identified in several of these tumours, it is the most likely driver, although the mechanism by which it drives tumour formation is unknown. The question that matters most for both pathobiology and management is whether these tumours can progress to systemic disease. The supernumerary ring chromosomes characteristic of *MDM2*-amplified low-grade osteosarcoma are thought to arise from chromothripsis of chromosome 12 followed by selective amplification of the *MDM2*/*CDK4* segment, possibly through breakage–fusion–bridge cycles,^26–29^ which raises the possibility that a chromothriptic chromosome 12 without an amplicon could later acquire one. This cannot be tested in a single-time-point series. None of the 25 *MDM2*-non-amplified tumours showed evidence of such progression during follow-up, but until longer follow-up is available we recommend that *MDM2* status be reassessed in any recurrence or signs of rapid growth of a LAFOT.

The remaining four *MDM2*-non-amplified tumours were genomically heterogeneous; notably, two carried alterations affecting components of the Polycomb repressive complexes PRC1 and PRC2, and further cases are needed to determine whether these form a distinct subgroup. Because chromothripsis was not present in every tumour, the definition we propose rests on morphology, imaging and the absence of *MDM2* amplification rather than on the presence of chromothripsis, although demonstrating it is strongly supportive. The proposed criteria are summarised in Table 2.

**Table 2.** Proposed diagnostic criteria for locally aggressive fibro-osseous tumour of bone (LAFOT)

| **Criterion** | **Description** |
|---|---|
| **Essential** |  |
| Site | Intraosseous, usually intramedullary, tumour with permeative growth that entraps pre-existing lamellar bone and may permeate or breach the cortex |
| Morphology | Moderately cellular fibro-osseous tumour of bland to mildly atypical spindle cells in a fascicular or storiform arrangement, producing woven bone or osteoid with minimal or no osteoblastic rimming; low mitotic activity (fewer than 4 mitoses per 2 mm<sup>2</sup> in this series); no necrosis |
| No high-grade component | No area of high-grade sarcoma |
| *MDM2* status | No *MDM2* amplification |
| Exclusion of mimics | Other fibro-osseous and spindle cell lesions of bone excluded as appropriate to site, morphology and imaging |
| **Desirable (supportive, not required)** |  |
| Chromosome 12 chromothripsis | Isolated whole-chromosome 12 chromothripsis without a focal 12q13–15 amplicon, shown by whole genome sequencing or another genome-wide method (SNP array, low-coverage whole genome sequencing, optical genome mapping) |
| DNA methylation profile | Clusters with benign fibro-osseous tumours (between fibrous dysplasia and parosteal osteosarcoma), not with high-grade osteosarcoma |

SNP, single-nucleotide polymorphism.

### Diagnostic criteria and differential diagnosis

Detection of isolated chromosome 12 chromothripsis without *MDM2* amplification, in the appropriate histological and radiological context, is strongly supportive of LAFOT, although it is not required for the diagnosis. WGS is the most comprehensive method, since inferring chromothripsis depends on both copy number oscillation and clustered structural rearrangements.^18^ Chromothripsis also varies in extent, from the full-length events seen in our cases to segmental events around an amplicon, and lower-resolution methods may miss the less pronounced forms. SNP arrays, low-coverage WGS and optical genome mapping can also identify it. Targeted panels, including hybrid-capture assays with backbone probes for copy number calling, sample the genome discontinuously, and somatic copy number callers on capture data have shown low sensitivity and a high false-positive rate against an SNP array reference.^30^ Copy number inferred from methylation arrays is less sensitive still and carries no structural variant information.^31^ In our series, none of the four tumours with WGS-proven chromosome 12 chromothripsis and methylation data showed the oscillating copy number pattern on the array-derived profile, consistent with the largely copy-neutral nature of the event; an unremarkable methylation-array profile therefore does not exclude chromothripsis. Finally, RNA-based fusion detection may occasionally pick up stochastic junctions in chromothriptic regions; multiple candidate fusions distributed along chromosome 12 are at most an indirect clue and should prompt copy number analysis.

### Limitations

The principal limitations of this study are the size of the cohort, its retrospective design and the fact that not all patients received the same treatment. Follow-up is also relatively short: high-grade transformation in low-grade osteosarcoma has been reported to occur 15 years or more after the initial diagnosis,^10^ whereas median follow-up was 53 months in the *MDM2*-non-amplified group and 42 months in the *MDM2*-amplified group. Outcome data were unavailable for five patients with an *MDM2*-non-amplified tumour, and follow-up after curettage alone was short in most cases. In addition, fewer than half of the *MDM2*-non-amplified tumours were genomically characterised.

Nevertheless, this study provides initial evidence that distinguishing these two morphologically similar tumours is clinically relevant.

## Conclusion

We propose the term locally aggressive fibro-osseous tumour of bone (LAFOT) for cases fulfilling the histological and imaging criteria for LGCOS, but lacking *MDM2* amplification. The term “locally aggressive” reflects the fact that all these tumours permeate host bone, many breached the cortex and may persist if incompletely excised, but notably none of the 25 tumours underwent high-grade transformation, and none of the 20 patients with follow-up developed metastasis or died. We therefore consider these tumours best classed in the intermediate (locally aggressive) category of tumours as defined by the WHO. Our findings also support making *MDM2* amplification an essential criterion for the diagnosis of LGCOS. Additional series and longer follow-up of the cases already identified are required to confirm or revise the proposed nomenclature.

## Author Contributions

Conceptualisation: FHdF, AMF, FA. Formal analysis: FHdF, AMF, FA, YL, IV, IvB , POD, ICC, SdN, KJ. Writing of the original draft: FHdF, FA. Review and editing: FHdF, AMF, FA, YL, IV, KJ, RT, POD, ICC, SdN, IvB.

## Data Availability Statement

Data supporting the findings of this study are available from the corresponding author on reasonable request. Whole genome sequencing data generated within the 100,000 Genomes Project and the NHS Genomic Medicine Service are held by Genomics England and are available through the Genomics England Research Environment subject to their access policies. Access to the National Genomic Research Library is available to approved researchers through the Genomics England Research Environment (https://www.genomicsengland.co.uk/research).

## Declaration of generative AI and AI-assisted technologies in the manuscript preparation process

During the preparation of this work the authors used Claude to proofread the manuscript. After using this tool, the authors reviewed and edited the content as needed and take full responsibility for the content of the publication.

## Ethics Approval and Consent to Participate

The study was approved by the Swedish Ethical Review Authority (reference 2026-06780-01). Use of the samples for this research project (project no: EC17.14) was granted by the UCL/UCLH Biobank Ethics Committee, a committee approved by the National Research Ethics Committee (Integrated Research Application System (IRAS) project identifier: 272816). The samples included in the project were held at RNOH, a UCL satellite licensed Human Tissue Authority-approved premises (licence no. 12055).

The study was conducted in accordance with the Declaration of Helsinki.

## Data Availability

All data produced in the present study are available upon reasonable request to the authors.

## Acknowledgements

We thank the patients and their families for contributing to this research, the healthcare workers who cared for the patients, and the UCL/UCLH Biobank for Health and Disease and RNOH Biobank teams. We would like to thank technologists, administrative staff, and Clinical Scientists at the North Thames Genomic Medicine Service as well as Genomic Medicine Center Karolinska and Clinical Genomics, Stockholm for their coordination, preparation, and genomic analysis of samples for WGS. We are grateful to Dr Petra Balough, Prof Daniel Baumhoer, Dr Michael Farrell, Dr Jonathan Davey, Dr Petra Dildey, Prof Rob Pollock, Dr Vasilios Karavasilis, Prof Leona Doyle, Dr Amy Young, Dr Laura Hiemcke-Jiwa and Prof Aurelie Fabre for providing follow-up data on consultation cases. We thank Dr Meera Hameed for providing the methylation data of the cases reported by Saoud et al. The authors would like to thank the International Skeletal Society (ISS) for sponsoring the travel costs for Felix Haglund de Flon’s fellowship at the Royal National Orthopedic Hospital, London, UK.

We gratefully acknowledge the participants of the National Genomic Research Library (NGRL), whose contributions made this research possible. Secure access to the NGRL under project ID 116 was provided by Genomics England, which delivers the NGRL in partnership with NHS England, and is wholly owned by the UK Department of Health and Social Care. The NGRL contains participants’ health data collected by the NHS as part of their care, along with samples and data from their participation in research, for which fully informed consent has been obtained. This includes genomic and clinical data provided through the NHS Genomic Medicine Service, as well as data obtained through research studies, including the 100,000 Genomes Project and the Generation Study, both of which are delivered in partnership with the NHS, and from other research cohorts involving external collaborators.

---

**Supplementary Figure S1.** Case 2 (*ADPRS::DLG2*, t(1;11)(p34.3;q14.1)). **(A)** Genome-wide circos plot: few structural variants, including the interchromosomal 1;11 junction, on a near-triploid (whole-genome-doubled) background. **(B)** Chromosome 12 reconstruction: a single deletion-type rearrangement at 23–44 Mb and no clustered rearrangements or copy number oscillation; the noisy copy number profile reflects low tumour purity. Plot conventions as in Figure 4.

**Supplementary Figure S2.** Case 7 (chromosome 7 amplicon). **(A)** Genome-wide circos plot: structural variants are confined to chromosome 7. **(B)** Chromosome 7 reconstruction: segmental amplification to copy number ≥8 involving *CARD11*, *RAC1*, *EGFR*, *SMO* and *BRAF* on an otherwise single-copy chromosome. **(C)** Chromosome 12 reconstruction, unremarkable at copy number 2. Plot conventions as in Figure 4.

**Supplementary Figure S3.** Case 23 (*PHC3::FBRS*, t(3;16)(q26.2;p11.2)). **(A)** Genome-wide circos plot: a diploid genome with sparse structural variants, including the reciprocal 3;16 translocation, and no chromosome 12 event. **(B)** Chromosome 3 reconstruction: the breakpoint at *PHC3* (3q26.2) joined to chromosome 16 (green) and a second junction to chromosome 1. **(C)** Chromosome 16 reconstruction: the reciprocal breakpoint at *FBRS* (16p11.2) joined to chromosome 3. **(D)** Chromosome 12 reconstruction, unremarkable at copy number 2. Plot conventions as in Figure 4.

## References

1. Kurt AM, Unni KK, McLeod RA, Pritchard DJ. Low-grade intraosseous osteosarcoma. Cancer. 1990;65(6):1418–1428.

2. Choong PF, Pritchard DJ, Rock MG, Sim FH, McLeod RA, Unni KK. Low grade central osteogenic sarcoma. A long-term follow-up of 20 patients. Clin Orthop Relat Res. 1996;(322):198–206.

3. WHO Classification of Tumours Editorial Board. Soft Tissue and Bone Tumours. 6th ed. International Agency for Research on Cancer; 2026. WHO Classification of Tumours series, vol 3.

4. Andresen KJ, Sundaram M, Unni KK, Sim FH. Imaging features of low-grade central osteosarcoma of the long bones and pelvis. Skeletal Radiol. 2004;33(7):373–379.

5. Dujardin F, Binh MB, Bouvier C, et al. MDM2 and CDK4 immunohistochemistry is a valuable tool in the differential diagnosis of low-grade osteosarcomas and other primary fibro-osseous lesions of the bone. Mod Pathol. 2011;24(5):624–637.

6. Yoshida A, Ushiku T, Motoi T, et al. Immunohistochemical analysis of MDM2 and CDK4 distinguishes low-grade osteosarcoma from benign mimics. Mod Pathol. 2010;23(9):1279–1288.

7. Salinas-Souza C, De Andrea C, Bihl M, et al. GNAS mutations are not detected in parosteal and low-grade central osteosarcomas. Mod Pathol. 2015;28(10):1336–1342.

8. Oliveira AM, Perez-Atayde AR, Inwards CY, et al. USP6 and CDH11 oncogenes identify the neoplastic cell in primary aneurysmal bone cysts and are absent in so-called secondary aneurysmal bone cysts. Am J Pathol. 2004;165(5):1773–1780.

9. Amary F, Berisha F, Ye H, et al. H3F3A (histone 3.3) G34W immunohistochemistry: a reliable marker defining benign and malignant giant cell tumor of bone. Am J Surg Pathol. 2017;41(8):1059–1068.

10. Righi A, Paioli A, Dei Tos AP, et al. High-grade focal areas in low-grade central osteosarcoma: high-grade or still low-grade osteosarcoma? Clin Sarcoma Res. 2015;5:23.

11. Saoud C, Zhang Y, Benhamida J, et al. Low-grade fibro-osseous lesions with isolated chromosome 12 chromothripsis: a distinct entity or a low-grade central osteosarcoma with a novel driver? Mod Pathol. 2026;39:100931.

12. He X, Pang Z, Zhang X, et al. Consistent amplification of FRS2 and MDM2 in low-grade osteosarcoma: a genetic study of 22 cases with clinicopathologic analysis. Am J Surg Pathol. 2018;42(9):1143–1155.

13. Tarkkanen M, Böhling T, Gamberi G, et al. Comparative genomic hybridization of low-grade central osteosarcoma. Mod Pathol. 1998;11(5):421–426.

14. Espejo Valle-Inclan J, De Noon S, Trevers K, et al. Ongoing chromothripsis underpins osteosarcoma genome complexity and clonal evolution. Cell. 2025;188(2):352–370.e22.

15. WHO Classification of Tumours Editorial Board. Soft Tissue and Bone Tumours. 5th ed. International Agency for Research on Cancer; 2020. WHO Classification of Tumours series, vol 3.

16. Genomics England. The National Genomic Research Library. figshare. 2024. doi:10.6084/m9.figshare.4530893

17. Stephens PJ, Greenman CD, Fu B, et al. Massive genomic rearrangement acquired in a single catastrophic event during cancer development. Cell. 2011;144(1):27–40.

18. Korbel JO, Campbell PJ. Criteria for inference of chromothripsis in cancer genomes. Cell. 2013;152(6):1226–1236.

19. Cortés-Ciriano I, Lee JJ, Xi R, et al. Comprehensive analysis of chromothripsis in 2,658 human cancers using whole-genome sequencing. Nat Genet. 2020;52(3):331–341.

20. Koelsche C, Schrimpf D, Stichel D, et al. Sarcoma classification by DNA methylation profiling. Nat Commun. 2021;12(1):498.

21. Lyskjær I, De Noon S, Tirabosco R, et al. DNA methylation-based profiling of bone and soft tissue tumours: a validation study of the "DKFZ Sarcoma Classifier". J Pathol Clin Res. 2021;7(4):350–360.

22. Zhou W, Triche TJ Jr, Laird PW, Shen H. SeSAMe: reducing artifactual detection of DNA methylation by Infinium BeadChips in genomic deletions. Nucleic Acids Res. 2018;46(20):e123.

23. Ritchie ME, Phipson B, Wu D, et al. limma powers differential expression analyses for RNA- sequencing and microarray studies. Nucleic Acids Res. 2015;43(7):e47.

24. McInnes L, Healy J, Melville J. UMAP: uniform manifold approximation and projection for dimension reduction. *arXiv*. Preprint posted online February 9, 2018. doi:10.48550/arXiv.1802.03426

25. Richards S, Aziz N, Bale S, et al. Standards and guidelines for the interpretation of sequence variants: a joint consensus recommendation of the American College of Medical Genetics and Genomics and the Association for Molecular Pathology. Genet Med. 2015;17(5):405–424.

26. Saba KH, Difilippo V, Styring E, et al. CDK4 is co-amplified with either TP53 promoter gene fusions or MDM2 through distinct mechanisms in osteosarcoma. NPJ Genom Med. 2024;9(1):42.

27. Shoshani O, Brunner SF, Yaeger R, et al. Chromothripsis drives the evolution of gene amplification in cancer. Nature. 2021;591(7848):137–141.

28. Garsed DW, Marshall OJ, Corbin VDA, et al. The architecture and evolution of cancer neochromosomes. Cancer Cell. 2014;26(5):653–667.

29. Rosswog C, Bartenhagen C, Welte A, et al. Chromothripsis followed by circular recombination drives oncogene amplification in human cancer. Nat Genet. 2021;53(12):1673–1685.

30. Rieber N, Bohnert R, Ziehm U, Jansen G. Reliability of algorithmic somatic copy number alteration detection from targeted capture data. Bioinformatics. 2017;33(18):2791–2798.

31. Feber A, Guilhamon P, Lechner M, et al. Using high-density DNA methylation arrays to profile copy number alterations. Genome Biol. 2014;15(2):R30.

