## Supplementary figures and images for "Locally Aggressive Fibro-Osseous Tumour of Bone: an *MDM2*-non- amplified mimic of low-grade central osteosarcoma"

### FigureS1_case2.png

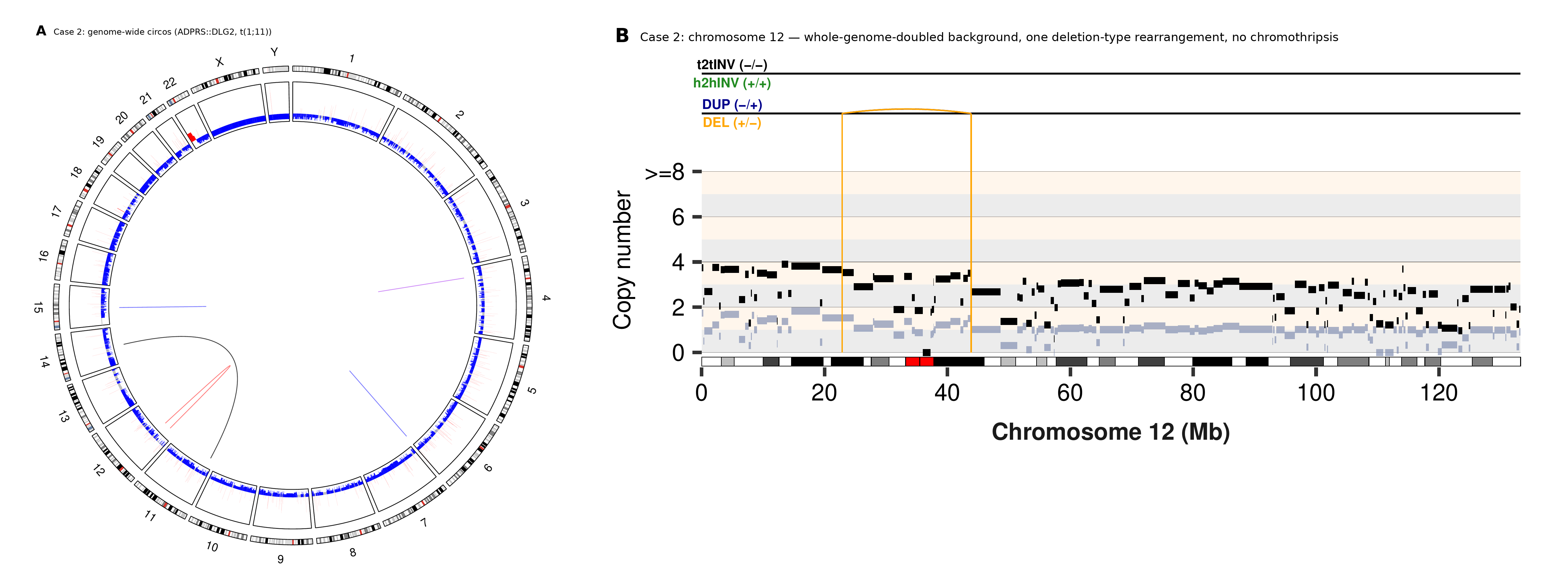

### FigureS2_case7.png

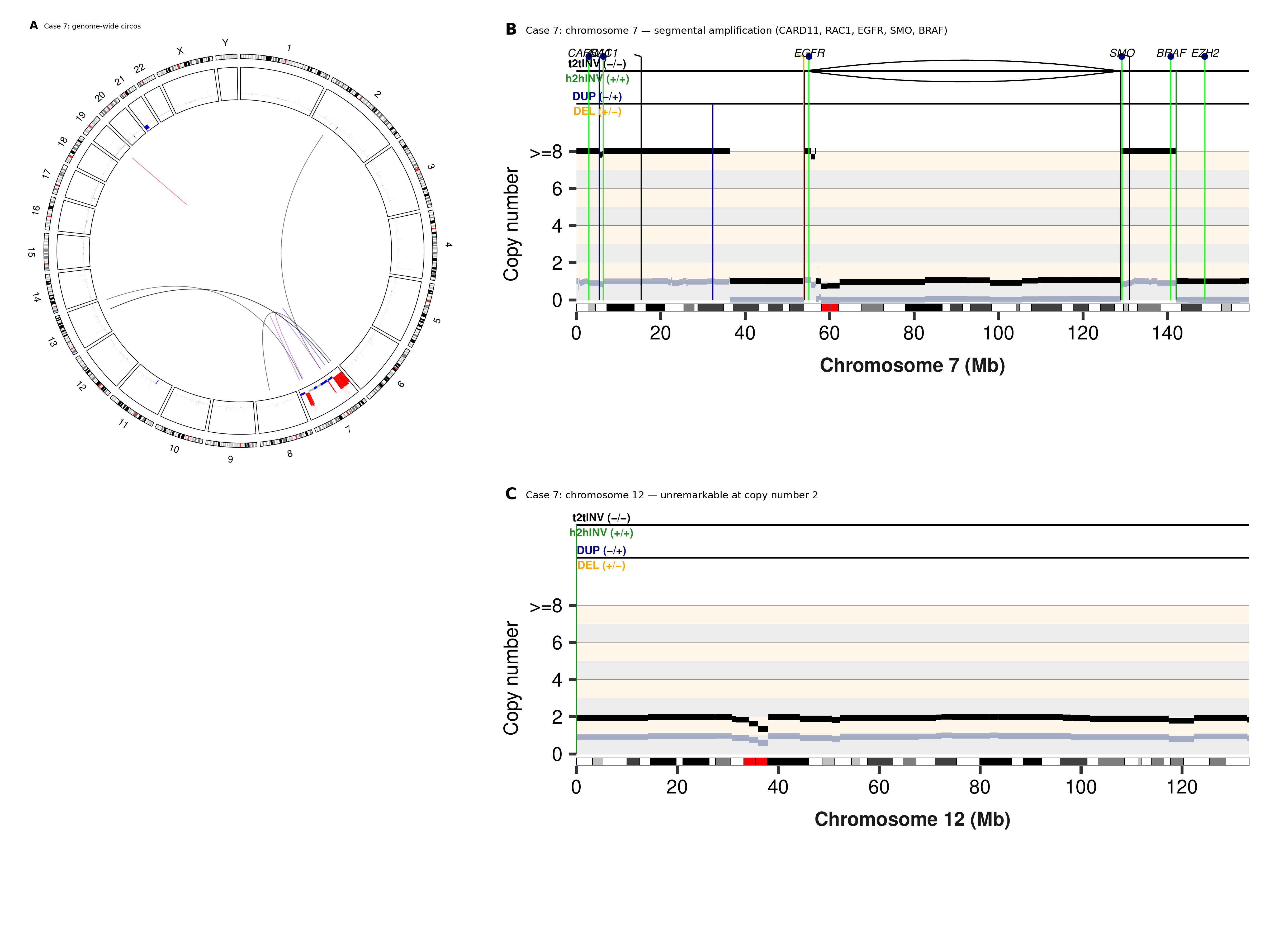

### FigureS3_case23.png

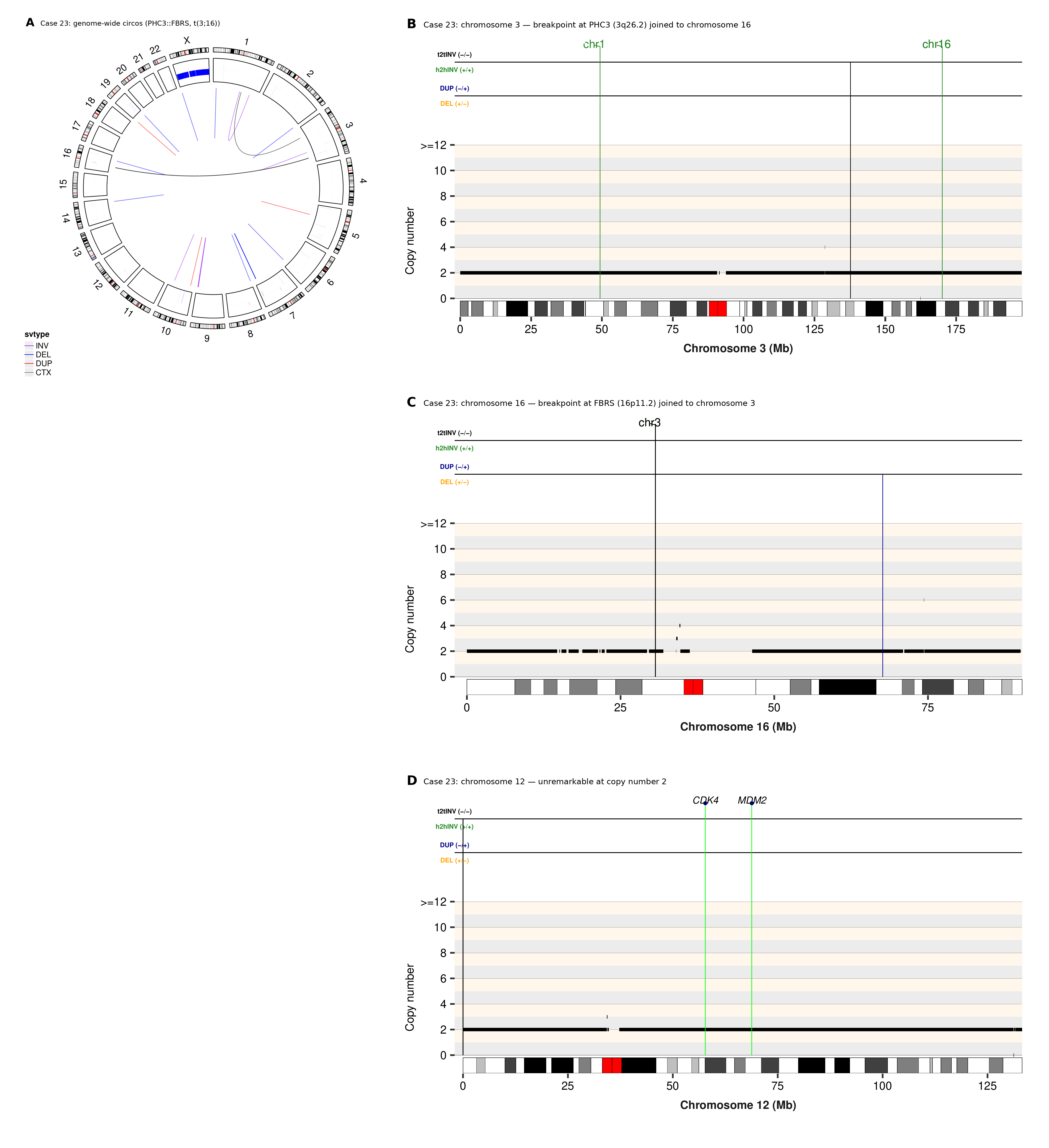
